# Subthalamic Deep Brain Stimulation Modulates Disparity-Driven but not Blur-Driven Vergence in Parkinson’s Disease

**DOI:** 10.64898/2026.12.10.26370184

**Authors:** Ibrahim M. Quagraine, Palak Gupta, Pooja Nambiar, Hanieh Agharazi, Camilla Kilbane, Aasef G. Shaikh, Fatema F. Ghasia

## Abstract

**Purpose:** We examined whether subthalamic deep brain stimulation (STN DBS) modulates disparity-plus-blur and blur-only vergence in Parkinson’s disease (PD) and whether baseline measures predict DBS responses.

**Methods:** We studied 28 participants with PD and bilateral STN DBS with stimulation ON and OFF. Near point of convergence was measured with a pen target. Video-oculography recorded responses to target steps between 30 and 244 cm during binocular (disparity-plus-blur) and monocular (blur-only) viewing. Exploratory predictor analyses adjusted for DBS-off outcomes and used leave-one-patient-out cross-validation.

**Results:** Under binocular viewing, DBS increased vergence gain, shortened latency, and improved post-vergence gaze stability. DBS also improved the pen-target near point of convergence. Under monocular viewing, DBS reduced post-vergence eye velocity, with no change in gain or latency. Vergence gain was lower for divergence than for convergence across viewing and stimulation conditions. Baseline divergence gain improved prediction of the proportions of combined saccade–vergence and wrong-direction responses during stimulation, reducing held-out mean squared error by 31.4%–50.6%. No baseline clinical measure was significantly associated with DBS-related changes after correction for multiple comparisons.

**Conclusions:** STN DBS had broader effects on binocular vergence than on blur-only vergence, suggesting preferential modulation of disparity-driven vergence in PD.

## Introduction

Parkinson’s disease (PD), characterized by tremor, bradykinesia, and rigidity [1], also disrupts visual processing through afferent pathways and efferent ocular motor control [2, 3]. Binocular abnormalities, including vergence insufficiency and misalignment, contribute to fatigue during reading and other sustained viewing tasks [4–6]. Impaired depth perception may also compromise judgments of steps, curbs, and other obstacles, thereby increasing fall risk [7, 8].

Vergence aligns the eyes on targets at different depths. Retinal disparity drives fusional vergence during binocular viewing, whereas blur evokes accommodative vergence, during monocular viewing [9, 10]. Both signals converge in the midbrain near-response network, including the supraoculomotor area, with modulation by cerebellar fastigial and interpositus nuclei [11–15].

Previous work demonstrated impaired disparity-driven vergence in PD, often requiring supplemental saccades to complete gaze shifts [16–18]. In contrast, blur-driven responses were comparable to those of age-matched controls, although smaller than disparity-driven responses [19]. This dissociation suggests that PD preferentially impairs disparity processing rather than general vergence generation, implicating pathways upstream of midbrain near-response neurons, potentially within basal ganglia–cerebellar networks [19].

Subthalamic deep brain stimulation (STN DBS) treats PD motor symptoms [20] and may modulate ocular motor control through basal ganglia connections with frontal eye fields, superior colliculus [21], and cerebellum [22][23]. DBS shortens saccade latency, improves memory-guided saccade accuracy [24–27], modifies fixational eye movements, and affects heading perception [28–30].

We compared DBS effects on binocular disparity-plus-blur and monocular blur-driven vergence. We hypothesized that STN DBS would improve gain, initiation latency, and postvergence gaze stability for disparity-driven responses, without equivalent improvement in blur-driven responses.

## Methods

### Participants and design

The Cleveland Clinic and Louis Stokes Cleveland VA institutional review boards approved the study, conducted according to the Declaration of Helsinki; all participants consented. Study was registered under ClinicalTrials.gov (NCT06857851). We recruited 28 patients with PD and bilateral STN DBS, Hoehn and Yahr stage 2–4 off medication, stable medications and DBS settings for ≥6 months, and capacity to consent. Exclusions were dementia, uncontrolled depression or anxiety, focal brain lesions, other intracranial surgery, atypical parkinsonism, levodopa resistance, or vision-impairing ocular disease beyond corrected refractive error.

Participants remained on usual PD medication during both stimulation states to limit eye-tracking artifacts from dyskinesia, tremor, or head movements. DBS ON/OFF order was randomized, with approximately 20 minutes after each change for stimulation effects to develop or dissipate.

### Recording and viewing conditions

Binocular eye position recordings were obtained using an EyeLink 1000 Plus infrared video-oculography system (SR Research, Mississauga, ON, Canada) at a sampling rate of 500 Hz. The head was stabilized with a chin rest. A small target sticker was placed on the participant’s forehead to allow measurements of head movements and distance of the participant in relation to the camera while capturing binocular eye position data. Light-emitting diode (LED) targets were mounted on a bar along the mid-sagittal plane at distances of 30, 55, 150 and 244 cm (Fig. 1). Binocular trials were performed without an occluder. During monocular trials, an infrared-transparent occluder blocked vision in the covered eye while allowing the positions of both eyes to be recorded. Basic experimental setup was comparable to the previous studies [17–19, 31].

**Fig. 1.**
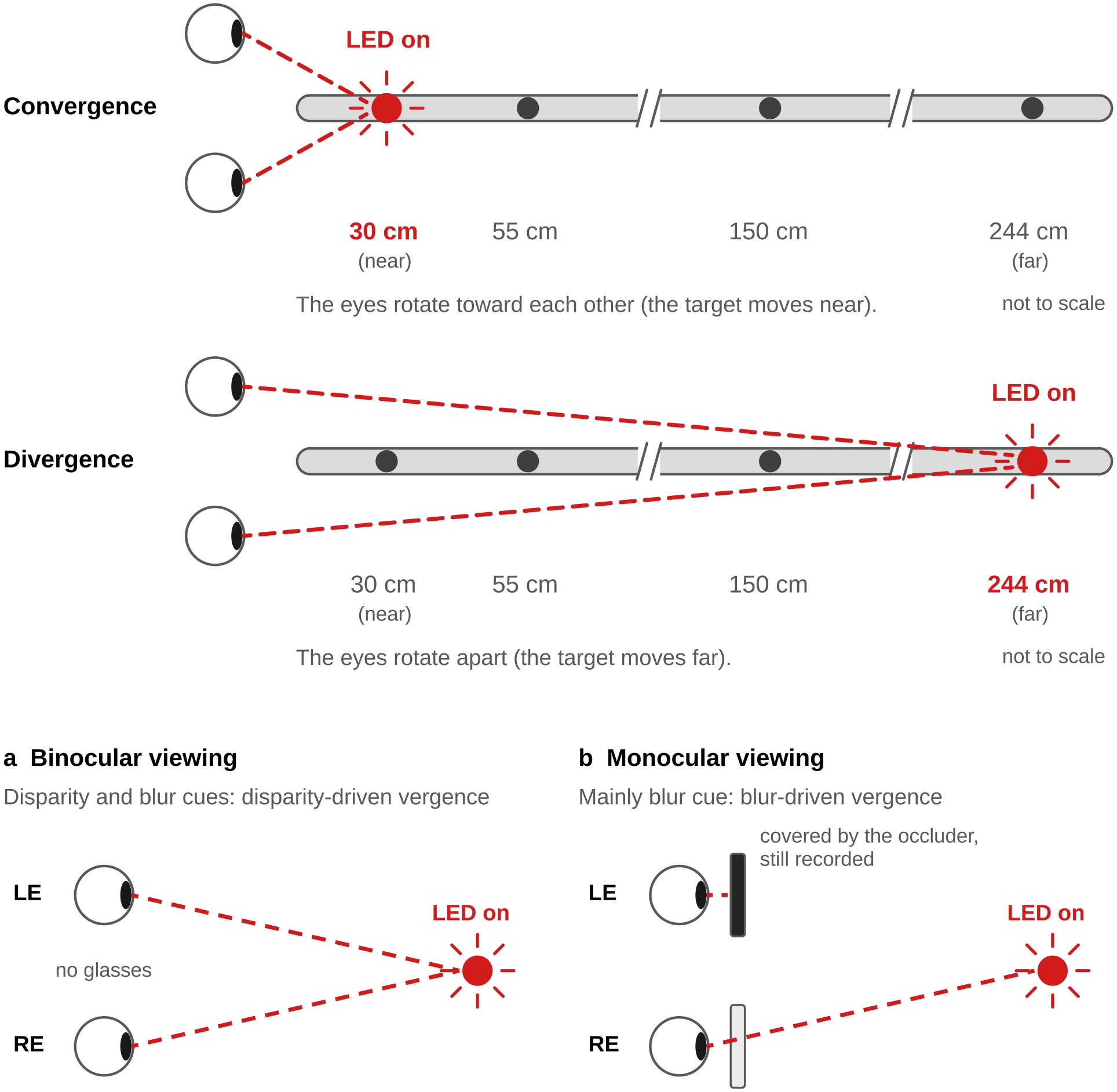
Experimental set-up. LED targets placed along the midline at 30, 55, 150 and 244 cm elicited convergence (far-to-near steps) or divergence (near-to-far steps). (a) Binocular (both eyes) viewing without glasses, in which both disparity and blur cues are available (disparity-driven vergence). (b) Monocular viewing, in which infrared-transparent occluder glasses cover one eye (here the left eye) for the whole block, so that disparity is removed and blur is the main remaining cue (blur-driven vergence), while the positions of both eyes are still recorded.

Convergence (looking distant to-near) or divergence (looking near-to distant-far) were tested as patients followed LED targets that turned on at distant and near locations under binocular and monocular viewing. Vergence demand ranged from approximately 4° to 12°. With both eyes viewing (binocular), each step changed both the disparity and the blur of the target, so the response is referred to as disparity-driven vergence [19]. With one eye viewing (monocular), the occluder removed the disparity cue, leaving blur as the main remaining cue, and the response is referred to as blur-driven vergence.

### Vergence analysis

Measured eye position signals were processed in MATLAB (R2024b; The MathWorks, Natick, MA, USA) [32] to remove blinks [33, 34]. Saccade latency was determined as the initiation time of the first conjugate saccade detected after the target jump, and the saccade detection was facilitated by Engbert’s algorithm [33]. Vergence was calculated as the difference between the horizontal positions of the left and right eyes. A vergence movement was defined as a period during which vergence velocity exceeded 3°/s in the direction of the target and the vergence angle changed by at least 0.2° [35, 36]. Vergence onset was defined as the time at which vergence velocity first exceeded this threshold, and vergence offset as the time at which vergence velocity fell below the threshold and remained below it for at least 50 ms, preventing brief decelerations from terminating movement detection. Total gaze shift was defined as the total change in vergence angle from movement onset to the maximum vergence position reached during the trial. Post-vergence gaze stability was evaluated during the period following peak vergence, reflecting the ability to maintain binocular alignment after completion of the vergence response. Saccades and blinks were identified and excluded from this interval, and vergence drift position and velocity were analyzed as measures of gaze-holding stability.

The outcome measures were vergence gain, total gaze-shift gain, vergence initiation latency, and post-vergence gaze stability, assessed using post-vergence position variance and drift velocity. Vergence gain was defined as the change in vergence angle from vergence onset to vergence offset, divided by the vergence demand. Total gaze-shift gain was defined as the total change in vergence angle from movement onset to the maximum vergence position reached during the trial, divided by the vergence demand. Gains were signed such that positive values indicated movement toward the target. Vergence initiation latency was defined as the time from target onset to vergence onset. Outcomes assessing post-vergence gaze-holding stability were post-vergence position variance, quantified as the log₁₀ variance of vergence position, and post-vergence drift velocity, quantified as the median vergence drift velocity during the post-vergence interval. Lower values for both measures reflected greater stability of binocular alignment following completion of the vergence response.

Trials were classified as pure vergence, vergence then saccade, saccade then vergence, saccade only, no movement, or movement in the wrong direction [16, 19, 35].

Secondary measures were first-saccade latency after the target step and saccade count, given previously reported DBS effects on saccade initiation [26, 28].

### Clinical measures

Near point of convergence (NPC) was measured in both DBS states by advancing an accommodative pen target toward the nose until either eye lost fixation or diplopia occurred. The closest sustainable fusion distance was recorded in centimeters; smaller distances indicated better convergence. Motor severity was measured using Unified Parkinson’s Disease Rating Scale Part III (UPDRS-III) during DBS ON and OFF.

### Statistical analysis

Analyses used SPSS 32 (IBM, Armonk, NY) linear mixed-effects models with restricted maximum likelihood, Type III tests, Satterthwaite degrees of freedom, and participant random intercepts. DBS state, convergence/divergence direction, and their interaction were fixed effects within each viewing condition. Estimated ON–OFF differences are reported with 95% confidence intervals and p values.

Combined models additionally tested DBS state × viewing condition and movement direction interactions. Strategy distributions were compared with χ^2^ tests after merging saccade-only, no-movement, and wrong-direction trials into one unsuccessful-response category (four categories total). For saccade latency and count, eight exploratory comparisons were adjusted using the Benjamini–Hochberg false discovery rate (FDR); adjusted p values are denoted q.

Paired t-tests compared clinical NPC and UPDRS-III (significance p<0.05). Monocular and viewing-condition interaction models were repeated separately for left- and right-eye viewing. Baseline demographic, clinical, and oculographic predictors of DBS-related changes were examined with Spearman correlations and multivariable regression adjusted for baseline outcome, age, and UPDRS-III. Leave-one-patient-out cross-validation assessed mean absolute prediction error; predictor families underwent FDR correction (q<0.05).

## Results

### Study population and clinical response

The clinical cohort comprised 28 patients; 1,813 vergence trials were analyzed (693 binocular, 1,120 monocular). Twenty-three patients had matched DBS OFF/ON binocular convergence and divergence recordings from the same visit (22 men, one woman; age 69.2±9.4 years, n=23; PD duration 12.5±6.9 years, n=22). Their UPDRS-III scores were 36.7±12.8 OFF and 14.0±6.3 ON. Across 25 paired clinical assessments, pen-target NPC improved from 23.58±9.39 to 18.64±11.19 cm (mean change −4.94 cm, 95% CI −8.22 to −1.66; paired t-test p=0.0048; Wilcoxon p=0.0060).

### Disparity-driven vergence became faster and steadier with STN DBS

Figure 2 illustrates representative disparity-driven responses from one participant under binocular viewing. With DBS off, convergence and divergence were initiated 0.23 and 0.34 s after the target step, reaching approximately one third of the vergence demand (vergence gain of 0.28 and 0.04 respectively and total gaze-shift gains of 0.31 and 0.29, respectively). The new vergence angle was then held unsteadily, with post-vergence position variances of −2.24 and −1.79 log₁₀ deg^2^ and drift velocities of 4.15 and 8.30°/s (Fig. 2, top). With DBS on, vergence in the same participant was initiated earlier (0.13 and 0.23 s), the eyes moved closer to the target position (vergence gain of 0.99 and 0.82 respectively and total gaze-shift gains of 1.08 and 0.91) and was followed by steady gaze holding, with post-vergence position variances of −2.70 and −2.87 log₁₀ deg^2^ and a drift velocity of about 1.39°/s after both movements (Fig. 2, bottom).

**Fig. 2.**
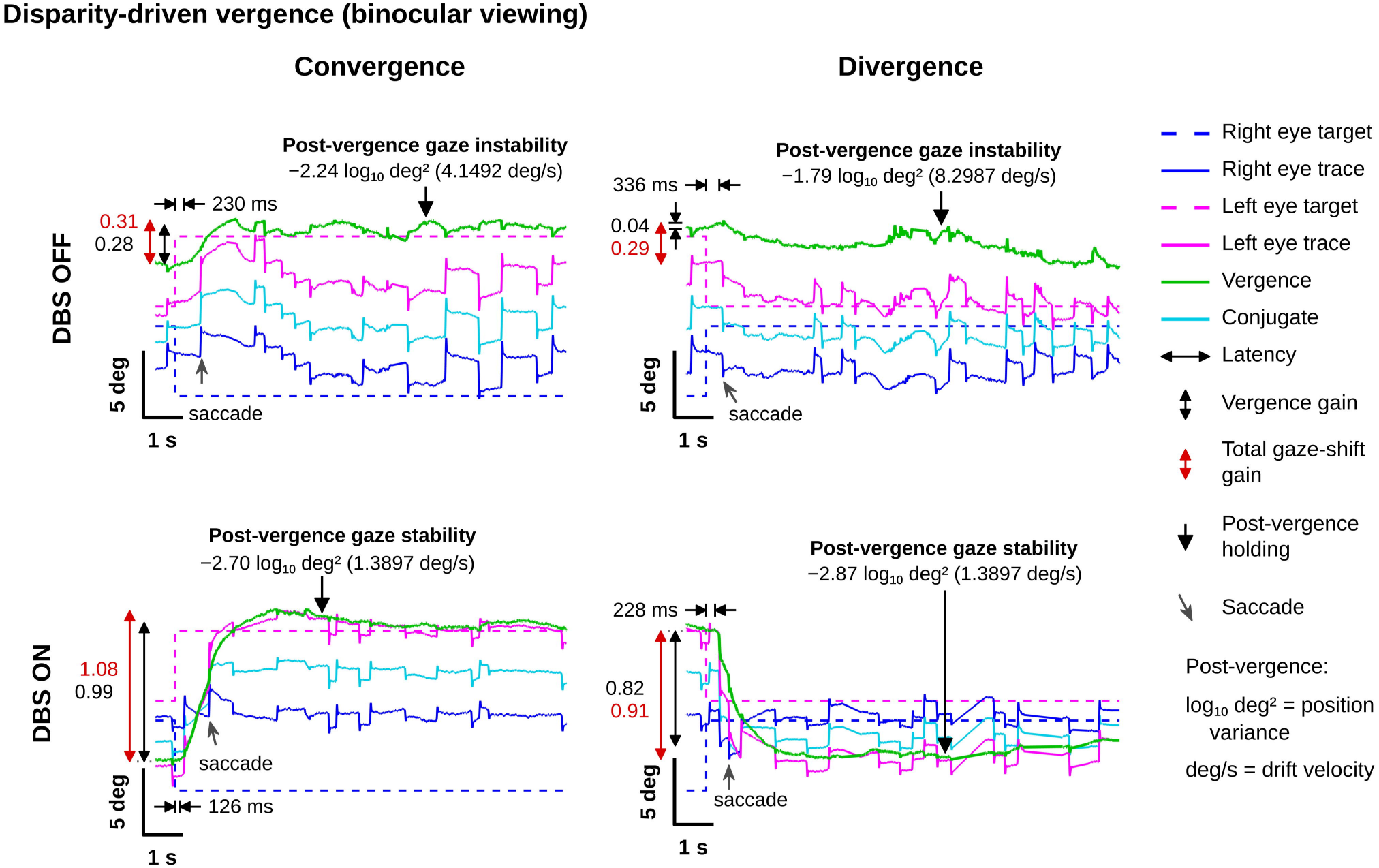
Representative disparity-driven vergence in one patient with STN DBS off and on. Convergence (left) and divergence (right) under binocular viewing with DBS off (top) and on (bottom). Solid lines = measured eye position (blue = right eye; magenta = left eye); dashed lines = target position; green trace = vergence; cyan trace = conjugate component. Horizontal double-headed arrow = vergence initiation latency (target step to vergence onset). Vertical double-headed arrows = vergence gain (black) and total gaze-shift gain (red), with the value for each trial shown beside the arrow. Small vergence changes are marked by two inward-pointing arrows. Single-headed arrow = post-vergence fusion-maintenance period, labeled as post-vergence gaze stability or instability, with position variance (log₁₀ deg^2^) and drift velocity (deg/s). Gray arrows = saccades accompanying vergence.

Figure 3 illustrates representative blur-driven responses from a participant under monocular viewing, with the left eye. In contrast to the binocular example, the responses fell well short of the target in both DBS states, with vergence gains of 0.26 and 0.02 with DBS off and 0.05 and 0.05 with DBS on, and total gaze-shift gains of 0.26 and 0.17 with DBS off and 0.15 and 0.22 with DBS on for convergence and divergence, respectively. With DBS on, post-vergence position variance was lower (−2.53 and −2.32 vs −2.25 and −2.21 log₁₀ deg^2^) and drift velocity was slower (2.80 vs 4.06°/s). Convergence was initiated at a similar latency in both states (0.60 vs 0.65 s), and although divergence was initiated earlier with DBS on (0.11 vs 0.21 s), the eyes still did not reach the target position.

**Fig. 3.**
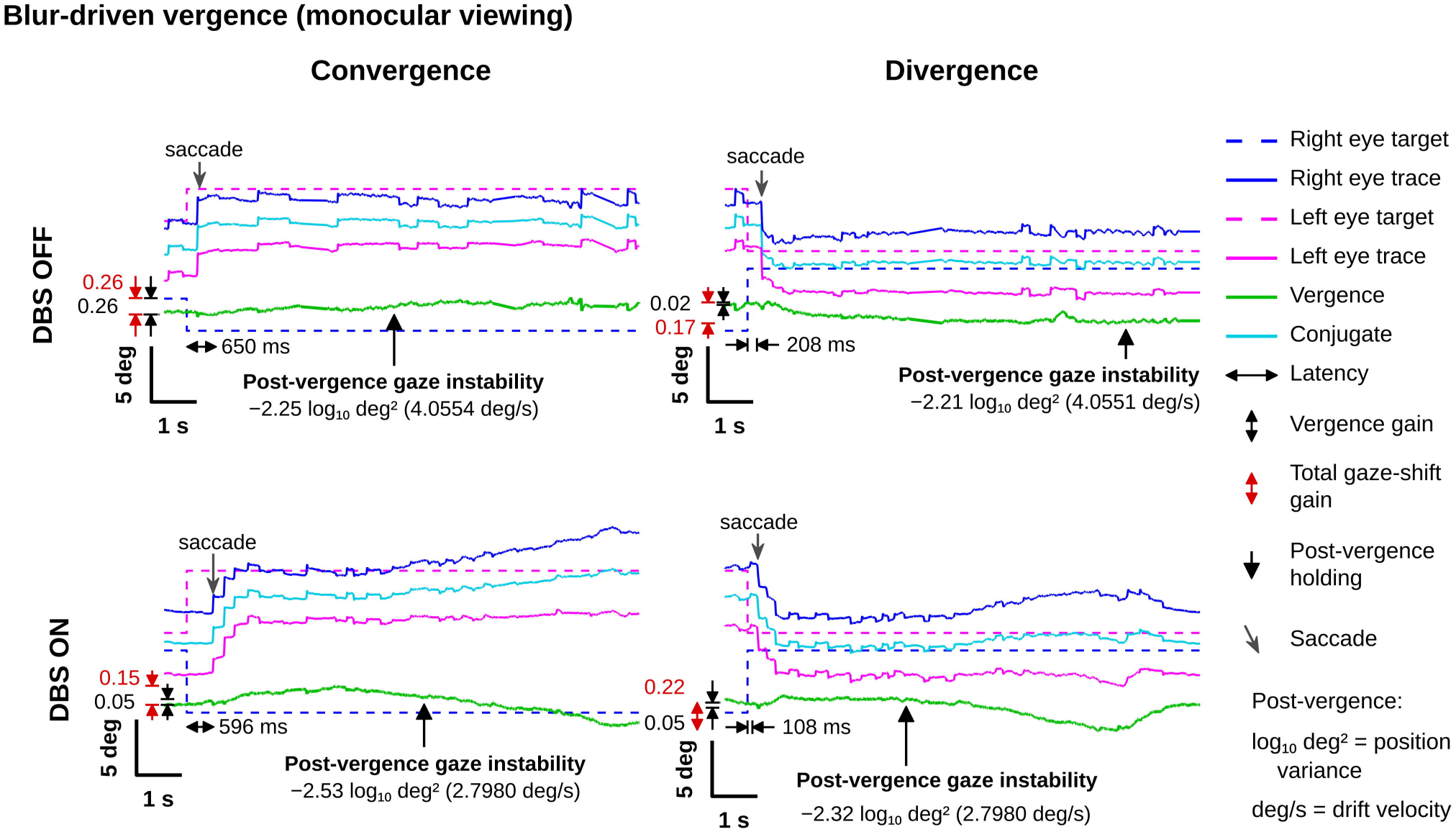
Representative blur-driven vergence in a second patient with STN DBS off and on. Convergence (left) and divergence (right) under monocular viewing (left eye viewing, right eye occluded) with DBS off (top) and on (bottom). The traces, symbols and annotations are as described in Fig. 2.

These examples suggested larger DBS effects on binocular than monocular vergence, motivating group comparisons of gain, latency, and postmovement stability.

### STN DBS improved the disparity-driven vergence responses

At the group level, DBS increased the vergence gain of disparity-driven vergence but not its total gaze-shift gain. Vergence gain was higher with DBS on for both convergence and divergence, with a significant main effect of DBS state (F = 5.69, p = 0.017). The increase was significant for divergence (ON − OFF difference +0.09, 95% CI 0.00 to 0.19, p = 0.047) but not for convergence (p = 0.14, Fig. 4a). Vergence gain was also lower for divergence than for convergence in both DBS states (main effect of movement direction, F = 8.80, p = 0.003). Total gaze-shift gain (p = 0.37 and 0.34, Fig. 4b) did not differ between DBS states.

**Fig. 4.**
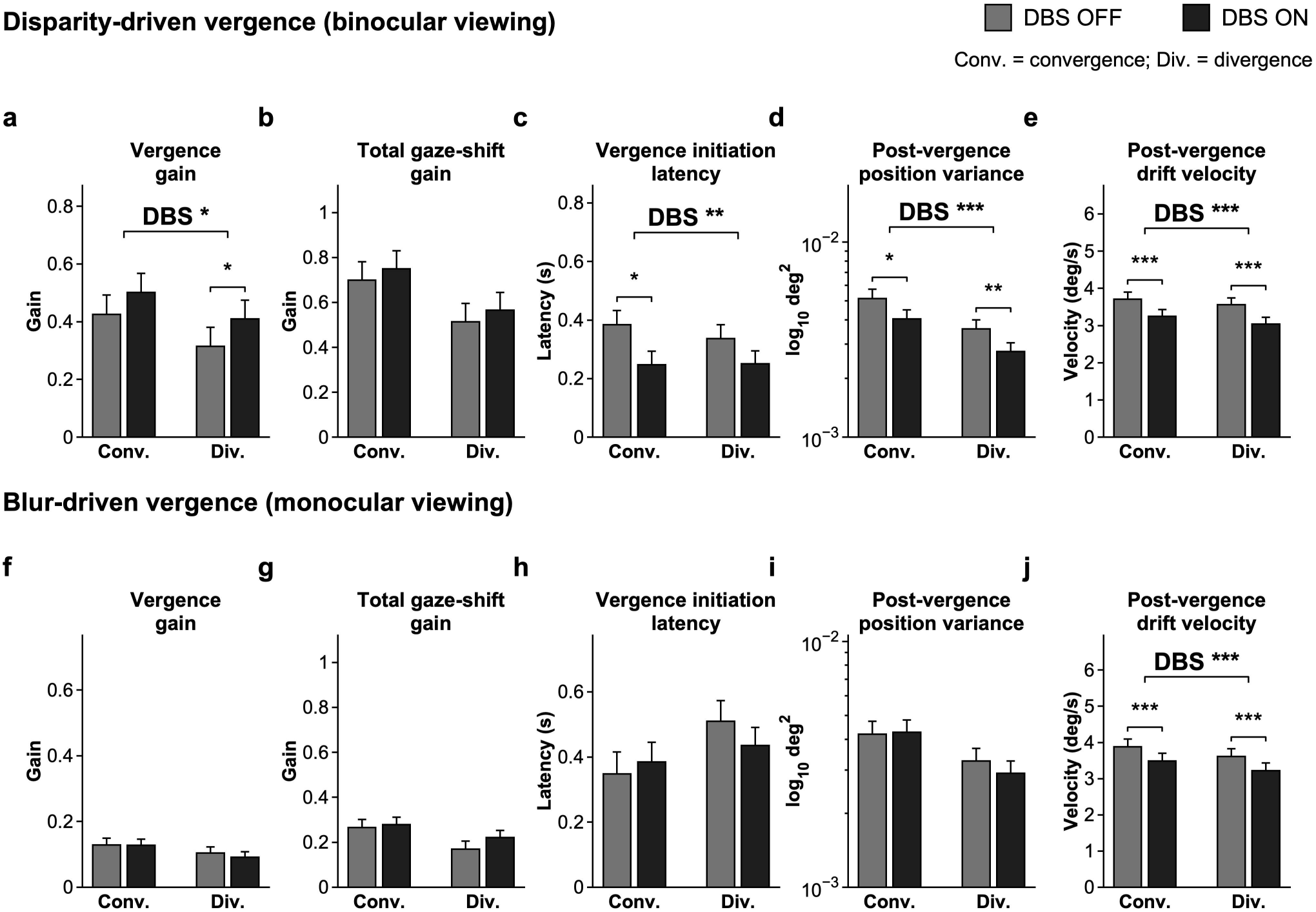
Group effects of STN DBS on vergence and post-vergence gaze stability. Disparity-driven vergence under binocular viewing (a–e) and blur-driven vergence under monocular viewing (f– j), each with DBS off and on. Panels show (a, f) vergence gain, (b, g) total gaze-shift gain, (c, h) vergence initiation latency, (d, i) post-vergence position variance (log₁₀ deg^2^) and (e, j) median post-vergence drift velocity during post-vergence gaze holding. Conv. = convergence; Div. = divergence. Bars: estimated marginal means ± SE from the mixed model (viewing eye included in the monocular models). *p < 0.05, **p < 0.01 and ***p < 0.001 for DBS on vs off comparisons. DBS brackets (a, c, d, e and j) = main effect of DBS state across convergence and divergence.

Binocular vergence initiation was faster ON (DBS effect F=8.07, p=0.005; Fig. 4c, Table 1). Convergence latency declined from 0.38 to 0.25 s (ON−OFF −0.14 s, 95% CI −0.25 to −0.03, p=0.016); divergence declined from 0.34 to 0.25 s without reaching significance (p=0.11).

**Table 1.** Effects of STN DBS on disparity-driven (binocular viewing) and blur-driven (monocular viewing) vergence. Values are ON − OFF differences (95% CI) estimated from the mixed models; means with DBS off and on are shown in Figs. 4 and 5. Interaction p, p value for the interaction between DBS state and viewing condition for that movement. For the secondary measures, q (Benjamini–Hochberg false discovery rate across the 8 comparisons) is given in place of p.

| **Measure** | **Movement** | **Disparity-driven: ON − OFF (95% CI)** | **p** | **Blur-driven: ON − OFF (95% CI)** | **p** | **Interaction p** |
|---|---|---|---|---|---|---|
| **Primary measures** |  |  |  |  |  |  |
| Vergence gain | Convergence | +0.08 (−0.02, 0.18) | 0.14 | −0.00 (−0.04, 0.04) | 0.99 | 0.31 |
|  | Divergence | +0.09 (0.00, 0.19) | 0.047 | −0.01 (−0.05, 0.02) | 0.47 | 0.017 |
| Total gaze-shift gain | Convergence | +0.05 (−0.06, 0.16) | 0.37 | +0.01 (−0.06, 0.09) | 0.71 | 0.98 |
|  | Divergence | +0.05 (−0.05, 0.16) | 0.34 | +0.05 (−0.02, 0.12) | 0.15 | 0.76 |
| Vergence initiation latency (s) | Convergence | −0.14 (−0.25, −0.03) | 0.016 | +0.04 (−0.11, 0.18) | 0.61 | 0.071 |
|  | Divergence | −0.09 (−0.19, 0.02) | 0.11 | −0.08 (−0.21, 0.05) | 0.26 | 0.99 |
| Post-vergence position variance (log<sub>10</sub> deg<sup>2</sup>) | Convergence | −0.10 (−0.19, −0.02) | 0.013 | +0.01 (−0.06, 0.07) | 0.85 | 0.078 |
|  | Divergence | −0.12 (−0.19, −0.04) | 0.004 | −0.05 (−0.11, 0.01) | 0.12 | 0.58 |
| Post-vergence drift velocity (°/s) | Convergence | −0.47 (−0.72, −0.22) | <0.001 | −0.39 (−0.61, −0.17) | <0.001 | 0.69 |
|  | Divergence | −0.52 (−0.76, −0.28) | <0.001 | −0.39 (−0.59, −0.19) | <0.001 | 0.75 |
| **Secondary measures (q in place of p)** |  |  |  |  |  |  |
| Saccade initiation latency (s) | Convergence | −0.20 (−0.38, −0.03) | 0.065 | −0.06 (−0.23, 0.11) | 0.54 | 0.23 |
|  | Divergence | −0.15 (−0.31, 0.01) | 0.15 | −0.18 (−0.33, −0.02) | 0.065 | 0.94 |
| Saccades during the response (n) | Convergence | +0.8 (−0.4, 2.1) | 0.27 | +0.7 (−0.3, 1.7) | 0.27 | 0.69 |
|  | Divergence | −0.1 (−1.2, 1.1) | 0.93 | +1.2 (0.2, 2.1) | 0.065 | 0.15 |

Consistent with the steadier holding in the representative binocular trials (Fig. 2), DBS made gaze holding of the new vergence angle more stable under binocular viewing (main effect of DBS state, F = 13.77, p < 0.001), with lower post-vergence position variance after both convergence (−0.10 log₁₀ deg^2^, 95% CI −0.19 to −0.02, p = 0.013, Fig. 4d) and divergence (−0.12 log₁₀ deg^2^, 95% CI −0.19 to −0.04, p = 0.004, Fig. 4d). In addition, DBS significantly reduced post-vergence drift velocity after both convergence and divergence (main effect of DBS state, F = 29.51, p < 0.001; Fig. 4e, Table 1). Following convergence, drift velocity decreased by 0.47°/s (95% CI −0.72 to −0.22), whereas following divergence it decreased by 0.52°/s (95% CI −0.76 to −0.28). Both effects were highly significant (p < 0.001). The effect of DBS did not differ between convergence and divergence (interaction between DBS state and movement direction, p = 0.74), indicating improved post-vergence gaze holding across both disparity-driven vergence movements.

### STN DBS had minimal effects on blur-driven vergence responses

At the group level, blur-driven vergence was substantially smaller than disparity-driven vergence, with total gaze-shift gains of 0.17–0.28 under monocular viewing compared with 0.51–0.75 under binocular viewing (viewing effect, all gains p < 0.001), in line with the hypometric responses in Fig. 3 and with the small blur-driven gains reported earlier in PD and in controls [19]. DBS did not alter the vergence gain of blur-driven vergence (convergence p = 0.99, divergence p = 0.47, Fig. 4f) or its total gaze-shift gain (p = 0.71 and 0.15, Fig. 4g, Table 1). For divergence, the DBS effect on vergence gain was larger under binocular than under monocular viewing (interaction between DBS state and viewing condition, p = 0.017), whereas the corresponding interaction for convergence was not significant (p = 0.31). Vergence initiation latency likewise did not differ between DBS states (p = 0.61 and 0.26, Fig. 4h).

Position variance after blur-driven vergence did not change at the group level (p = 0.85 and 0.12; Fig. 4i). DBS also significantly reduced post-vergence drift velocity after both convergence and divergence (main effect of DBS state, F = 24.53, p < 0.001; Fig. 4j, Table 1). Following convergence, drift velocity decreased by 0.39°/s (95% CI −0.61 to −0.17), and following divergence it decreased by 0.39°/s (95% CI −0.59 to −0.19). Both comparisons were significant (p < 0.001). The effect of DBS was similar for convergence and divergence (interaction between DBS state and movement direction, p > 0.99) and did not differ from that under binocular viewing (interaction between DBS state and viewing condition, p = 0.69 and 0.75), demonstrating enhanced post-vergence gaze holding during blur-driven vergence as well.

### Saccade-dependent vergence strategies remained unchanged with DBS

The vergence-associated saccades evident in the representative trials (Fig. 2 and 3) reflected a common eye-movement strategy used by participants across the cohort. Under binocular viewing, the most common strategy in both DBS states was vergence followed by a saccade, which accounted for 80% (DBS off) and 76% (DBS on) of convergence trials and 74% of divergence trials in both states (Fig. 5a). The distribution of movement strategies did not differ between DBS states (disparity-driven convergence χ^2^ (3) = 1.59, p = 0.66; divergence χ^2^ (3) = 1.48, p = 0.69), and pure vergence without an accompanying saccade remained uncommon (5– 10% of trials; Fig. 5a).

**Fig. 5.**
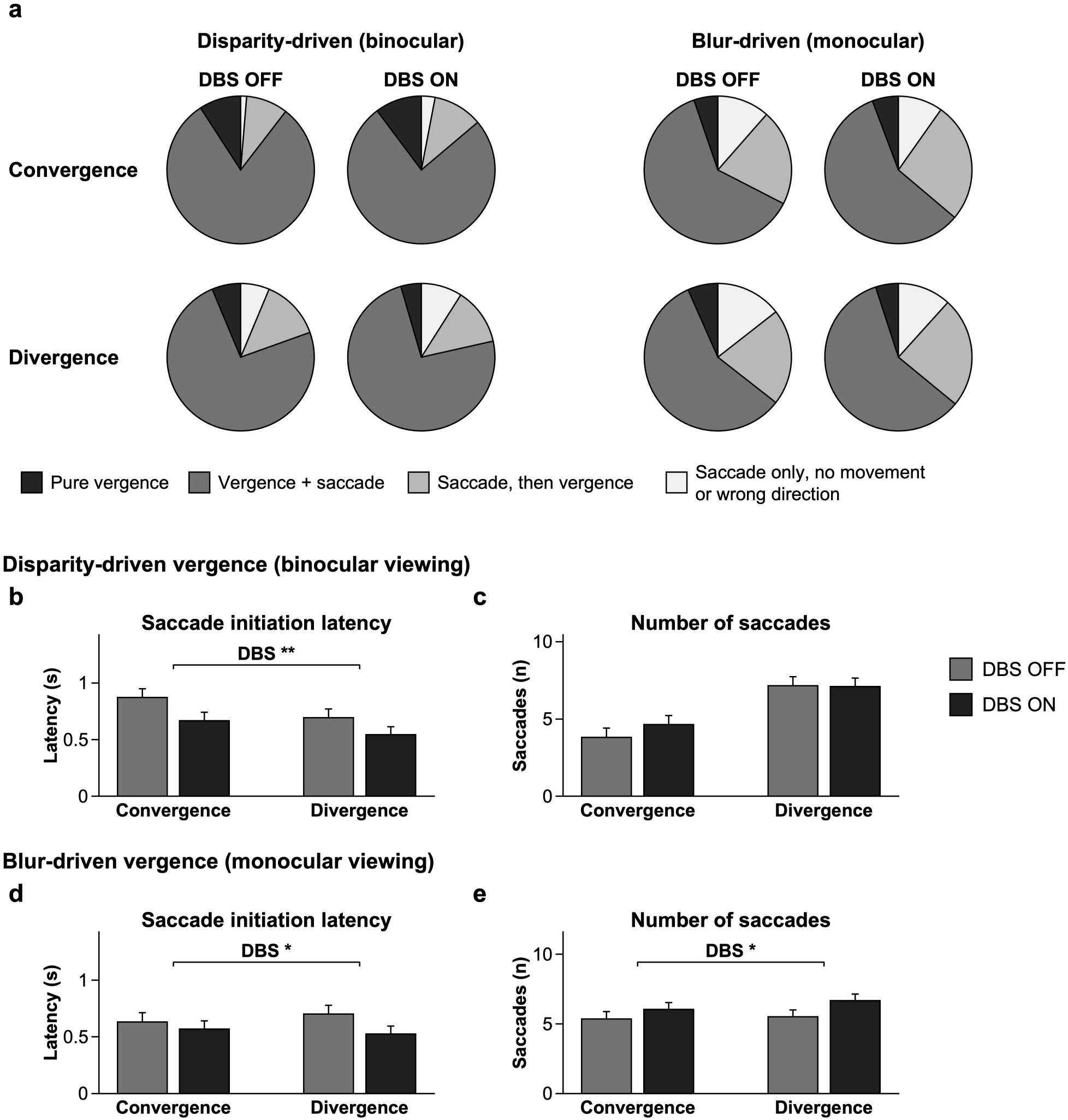
Vergence strategies and saccade measures with STN DBS off and on. (a) Distribution of vergence strategies for disparity-driven (binocular viewing, left) and blur-driven (monocular viewing, right) vergence. Black = pure vergence; dark grey = vergence followed by a saccade; light grey = saccade followed by vergence; white = saccade only, no movement or wrong direction. (b–e) Saccade measures during disparity-driven (b, c) and blur-driven (d, e) vergence: (b, d) saccade initiation latency, the time from the target step to the first saccade, and (c, e) number of saccades during the response. Bars: estimated marginal means ± SE from the mixed model. Brackets over both movements mark the main effect of DBS state on saccade initiation latency (b, d) and number of saccades (e): * p < 0.05, ** p < 0.01.

Under monocular viewing, responses were initiated by a saccade followed by vergence more frequently (21–26% of trials) than under binocular viewing (9–13% of trials; Fig. 5a). The remaining response types (saccade only, no response or movement in the wrong direction) together accounted for 1–9% of binocular trials and 10–14% of monocular trials. As under binocular viewing, DBS did not significantly alter the distribution of movement strategies during blur-driven convergence (χ^2^ (3) = 2.15, p = 0.54) or divergence (χ^2^ (3) = 2.26, p = 0.52; Fig. 5a).

### STN DBS shortened the latency of saccades accompanying vergence

Among trials in which vergence was accompanied by a saccade, the first saccade following the target step occurred earlier with DBS on under both binocular and monocular viewing (main effect of DBS state: binocular F = 7.95, p = 0.005; monocular F = 4.06, p = 0.044; Fig. 5b,d; Table 1). The largest reductions in saccade latency were observed for disparity-driven convergence (0.87 to 0.67 s, p = 0.024, q = 0.065) and blur-driven divergence (0.70 to 0.52 s, p = 0.024, q = 0.065).

Beyond its effect on saccade latency, STN DBS increased the number of saccades accompanying blur-driven vergence (main effect of DBS state under monocular viewing, F = 6.62, p = 0.010; Fig. 5e, Table 1). This increase was largest for divergence (5.5 to 6.7 saccades, p = 0.015), although this divergence-specific comparison did not survive FDR correction (q = 0.065). Under binocular viewing, the number of saccades accompanying disparity-driven vergence did not differ between DBS states (main effect of DBS state, F = 0.74, p = 0.39; Fig. 5c).

### The clinical near point of convergence improved with DBS when measured with a pen target

Although baseline NPC values varied considerably (range, 6–43 cm), the majority of participants (21/25, 84.0%) had an NPC greater than 15 cm with DBS off, indicating that convergence deficits were common within the cohort. Consistent with the improvement in vergence performance measured during eye tracking, the near point of convergence to pen target moved significantly closer with DBS on, improving from 23.6 ± 9.4 to 18.6 ± 11.2 cm (n = 25; mean change −4.9 cm, 95% CI −8.2 to −1.7; paired t = −3.11, p = 0.005; Fig. 6a). As expected, DBS also improved overall motor function, reducing the UPDRS-III motor score from 36.9 ± 11.8 to 14.3 ± 6.0 (n = 28; mean change −22.5, 95% CI −26.8 to −18.3; paired t = −10.90, p < 0.001; Fig. 6b).

**Fig. 6.**
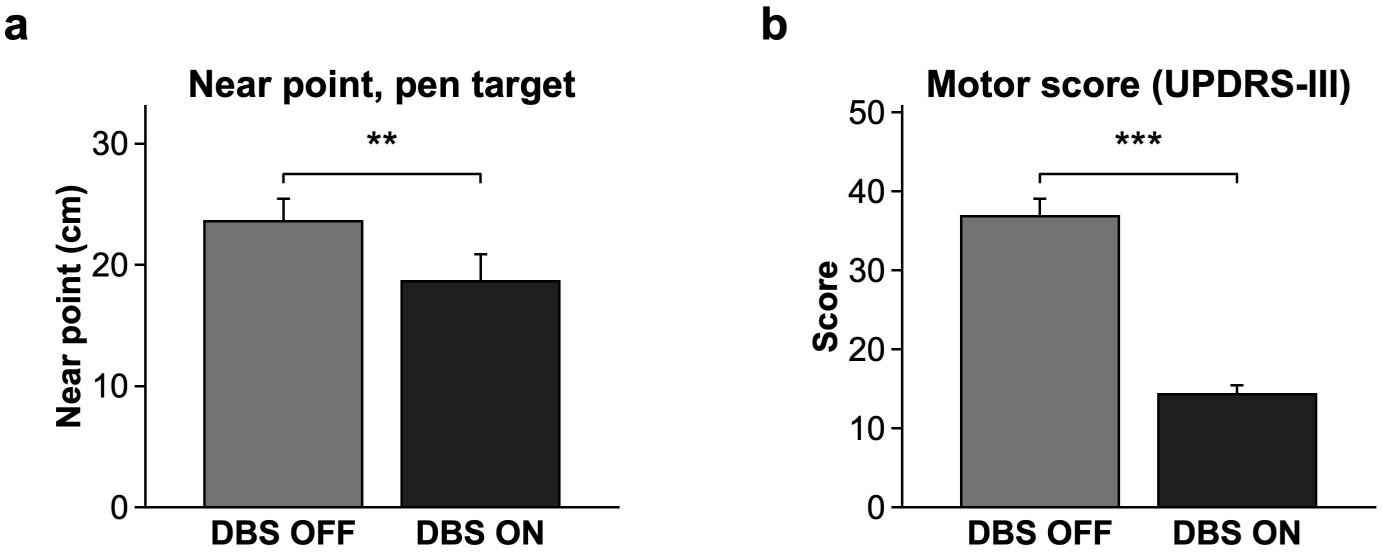
Clinical measures with STN DBS off and on. (a) Near point of convergence measured with a pen target (lower values indicate better convergence) and (b) motor score (UPDRS-III). Bars: mean ± SE across patients. ** p < 0.01, *** p < 0.001, paired t-test.

### Demographic and baseline clinical predictors of oculographic response

Among age, PD duration, baseline UPDRS-III, and baseline NPC, shorter disease duration was associated with greater DBS-related improvement in binocular endpoint accuracy (reduction in absolute total-gain error). Correlations were ρ=−0.756 for convergence (n=22, p=0.000047, FDR q=0.0125) and ρ=−0.703 for divergence (n=22, p=0.000265, q=0.0351), surviving correction across 265 clinical predictor–outcome comparisons.

Disease duration remained significant after baseline-error adjustment (convergence p=0.000014; divergence p=0.014). With additional age and baseline UPDRS-III adjustment, convergence improvement decreased by 0.0251 error units per disease year (β=−0.0251, 95% CI −0.0418 to −0.0085, p=0.0031; n=22); divergence was nonsignificant (β=−0.0222, 95% CI −0.0495 to 0.0050, p=0.109). Adding duration to baseline error reduced leave-one-patient-out mean absolute prediction error from 0.243 to 0.180 (26%) for convergence and 0.242 to 0.205 (15%) for divergence. External validation is lacking.

Age, baseline UPDRS-III, NPC, and other clinical measures did not reproducibly predict changes in latency, gain, holding, or strategy after FDR correction.

### Baseline oculographic predictors of DBS response

Baseline binocular intersaccadic gain and first vergence gain predicted changes in divergence response strategy after adjustment for baseline strategy proportions. For vergence–saccade proportions, adjusted p and FDR q were 8.66×10⁻⁷/0.00015 for intersaccadic gain and 0.000118/0.0088 for first gain. For reductions in wrong-direction proportions, they were 0.000396/0.0244 and 0.000154/0.0104, respectively. Higher baseline gains predicted larger modeled changes, but increased vergence–saccade recruitment does not necessarily indicate improvement. Several unadjusted correlations were weak or nonsignificant, limiting causal interpretation.

Adding first vergence gain to baseline strategy reduced leave-one-patient-out mean absolute error for divergence vergence–saccade change from 16.10 to 10.78 percentage points (12.07 with intersaccadic gain). Gain-based endpoint predictors share physiological and mathematical components with the outcome. Exploratorily, baseline monocular divergence wrong-direction proportion predicted total-gain-error improvement (ρ=0.753, FDR q=0.0045; baseline-outcome-adjusted p=0.00075, q=0.042).

## Discussion

Consistent with prior work showing selective disparity-driven deficits in PD [18, 19], STN DBS improved binocular vergence gain, initiation latency, and holding stability, while total gaze-shift gain remained unchanged. The greatest gain effect was in divergence, which is more impaired than convergence [37]. Monocular vergence gain, latency, and position variance were largely unaffected, consistent with relative preservation of blur-driven vergence in PD. The approximately 5-cm improvement in pen-target NPC and substantial UPDRS-III reduction accompanied these objective changes. Thus, DBS preferentially modulated disparity-supported vergence, rather than increasing overall gaze-shift amplitude.

These results suggest that stimulation improves vergence-specific control most where binocular deficits are greatest, while leaving the smaller blur-driven movement relatively unchanged.

What explains such discrepancy? In primates, disparity and blur signals are thought to converge on near-response neurons in the midbrain, which receive input from the posterior interpositus (associated with divergence) and caudal fastigial nuclei (associated with convergence) of the cerebellum [11–15, 38]. The STN projects to the cerebellar cortex through the pons [22], and the cerebellum is itself altered in PD [23, 39]. If DBS acted through this basal ganglia-cerebellar loop at a stage where PD disrupts disparity processing, it might be expected to improve disparity-driven vergence while having little effect on blur-driven vergence [19]. This interpretation is also consistent with our previous finding that blur-driven vergence is comparable between participants with PD and age-matched controls. Because blur-driven vergence declines with normal aging, the absence of a DBS effect may reflect both the relative preservation of this pathway in PD and a reduced opportunity for improvement compared with disparity-driven vergence.

Saccade initiation latency improved regardless of blur- or disparity-driven condition. The saccade and drift velocity measures suggest a second, more general effect. The first saccade occurred earlier and drift during holding was slower in both blur- and disparity-driven conditions, with no difference between them. Faster saccade initiation is the best-documented effect of STN DBS on eye movements [24–27], and our earlier work showed that STN DBS alters fixational eye movements [28, 29]. These findings are consistent with DBS acting at two levels, a general level that shortens saccade latency and stabilizes gaze irrespective of the available cue, and a disparity-related level that speeds and stabilizes vergence itself, although the present data cannot identify the pathways involved.

The two gaze holding measures differed between viewing conditions: post-vergence position variance improved only under binocular viewing, whereas post-vergence drift velocity improved in both. One interpretation is that variance reflects slow wandering of the vergence angle over the holding period, which disparity can correct, whereas drift velocity reflects moment-to-moment ocular instability. On this interpretation, DBS reduces fast instability in both conditions and additionally improves the disparity-driven maintenance of the vergence angle.

The clinical findings are consistent with this, as the near point measured with a pen target moved about 5 cm closer with DBS stimulation.

The improvement in the clinical near point of convergence with DBS is consistent with the observed improvements in disparity-driven vergence dynamics. The near point of convergence represents the closest distance at which a slowly approaching target can be maintained as single [40] and therefore reflects the ability to generate and sustain convergence under continuous visual feedback, with contributions from disparity, accommodative, proximal, and voluntary vergence mechanisms [9, 41–43]. In contrast, vergence gain in our paradigm quantifies the response to an abrupt step change in target depth and primarily reflects the dynamics of the initial vergence movement. The increase in vergence gain suggests a more effective initial convergence response, whereas the shorter initiation latency and improved post-vergence gaze stability may facilitate the maintenance of binocular fusion at closer viewing distances. Thus, the eye-tracking and clinical findings provide complementary evidence that STN DBS improves multiple aspects of convergence control.

Improved convergence could benefit reading and near work, which are often difficult in PD [4–6] and may reflect convergence insufficiency [8]. Nevertheless, responses remained hypometric and reliant on saccades. Previously reported associations of NPC and objective vergence metrics with vision-related quality of life and symptom burden support the clinical relevance of these findings [44].

Limitations include small, clinically heterogeneous samples and possible effects of subtype, severity, or progression on stimulation response. Accommodation was not measured directly; monocular trials therefore isolate disparity removal rather than quantify accommodative input. Age-related decline and relative preservation of blur-driven vergence in PD may restrict detectable improvement. Electrode localization and stimulation parameters were unavailable, and limited sex and racial diversity restrict generalizability. The exploratory predictor findings, particularly those linking overlapping gain and strategy metrics, warrant external validation. Nevertheless, the convergent binocular effects on initiation, gain, position variance, and drift support DBS modulation of disparity-related vergence control.

## Conclusions

STN DBS improved binocular disparity-supported vergence initiation, gain, and holding stability and reduced the clinical near point of convergence. Blur-driven gain, latency, and position variance remained largely unchanged, although postmovement drift and saccade latency improved in both viewing conditions. Vergence remained hypometric and saccade-dependent, indicating improved timing and maintenance rather than normalization of amplitude. Binocular and monocular testing therefore reveal distinct components of DBS-related ocular motor benefit in PD.

## Statements and Declarations

### Ethics approval

The study was approved by the Cleveland Clinic and Louis Stokes Cleveland VA Medical Center Institutional Review Board and conducted in accordance with the Declaration of Helsinki. The study was registered under clinicalTrials.gov (NCT06857851).

### Consent to participate

Written informed consent was obtained from all participants.

### Consent for publication

Not applicable. No identifying information about the participants is included.

### Data availability

De-identified data and analysis code are available from the corresponding author on reasonable request and subject to the data-sharing requirements of Cleveland Clinic and the United States Department of Veterans Affairs.

### Author contributions

I.M.Q.: data recording and collection, analysis code and pipelines, data analysis, figures and writing. H.A.: analysis code. P.N.: data analysis. P.G.: data collection. J.J.: vergence experiment set-up. A.G.S. and F.F.G.: study design, supervision and revision.

## Acknowledgements

We thank Jonathan Jacobs, PhD; Peggy Skelly, PhD; Sinem Beylergil, PhD; and Jordan Murray, PhD for their support.

## References

1. Kalia LV, Lang AE (2015) Parkinson’s disease. Lancet 386:896–912. 10.1016/s0140-6736(14)61393-3

2. Weil RS, Schrag AE, Warren JD, Crutch SJ, Lees AJ, Morris HR (2016) Visual dysfunction in Parkinson’s disease. Brain 139:2827–2843. 10.1093/brain/aww175

3. Sun YR, Beylergil SB, Gupta P, Ghasia FF, Shaikh AG (2023) Monitoring Eye Movement in Patients with Parkinson’s Disease: What Can It Tell Us? Eye Brain 15:101–112. 10.2147/eb.s384763

4. Biousse V, Skibell BC, Watts RL, Loupe DN, Drews-Botsch C, Newman NJ (2004) Ophthalmologic features of Parkinson’s disease. Neurology 62:177–180. 10.1212/01.wnl.0000103444.45882.d8

5. Almer Z, Klein KS, Marsh L, Gerstenhaber M, Repka MX (2012) Ocular Motor and Sensory Function in Parkinson’s Disease. Ophthalmology 119:178–182. 10.1016/j.ophtha.2011.06.040

6. Law C, Chriqui E, Kergoat MJ, et al (2017) Prevalence of Convergence Insufficiency-Type Symptomatology in Parkinson’s Disease. Can J Neurol Sci 44:562–566. 10.1017/cjn.2017.39

7. Ba F, Sang TT, He W, Fatehi J, Mostofi E, Zheng B (2022) Stereopsis and Eye Movement Abnormalities in Parkinson’s Disease and Their Clinical Implications. Front Aging Neurosci 14:783773. 10.3389/fnagi.2022.783773

8. Kang SL, Shaikh AG, Ghasia FF (2018) Vergence and Strabismus in Neurodegenerative Disorders. Front Neurol 9:299. 10.3389/fneur.2018.00299

9. Fincham EF, Walton J (1957) The reciprocal actions of accommodation and convergence. J Physiol 137:488–508. 10.1113/jphysiol.1957.sp005829

10. Gamlin PDR (1999) Subcortical neural circuits for ocular accommodation and vergence in primates. Ophthalmic Physiol Opt 19:81–89. 10.1046/j.1475-1313.1999.00434.x

11. Mays LE (1984) Neural control of vergence eye movements: convergence and divergence neurons in midbrain. J Neurophysiol 51:1091–1108. 10.1152/jn.1984.51.5.1091

12. May PJ, Porter JD, Gamlin PDR (1992) Interconnections between the primate cerebellum and midbrain near-response regions. J Comp Neurol 315:98–116. 10.1002/cne.903150108

13. Zhang H, Gamlin PDR (1998) Neurons in the Posterior Interposed Nucleus of the Cerebellum Related to Vergence and Accommodation. I. Steady-State Characteristics. J Neurophysiol 79:1255–1269. 10.1152/jn.1998.79.3.1255

14. Gamlin PDR, Yoon K, Zhang H (1996) The role of cerebro-ponto-cerebellar pathways in the control of vergence eye movements. Eye 10:167–171. 10.1038/eye.1996.42

15. Gamlin PDR (2002) Neural Mechanisms for the Control of Vergence Eye Movements. Ann N Y Acad Sci 956:264–272. 10.1111/j.1749-6632.2002.tb02825.x

16. Gupta P, Beylergil S, Murray J, Kilbane C, Ghasia FF, Shaikh AG (2021) Computational models to delineate 3D gaze-shift strategies in Parkinson’s disease. J Neural Eng 18:0460a5. 10.1088/1741-2552/ac123e

17. Gupta P, Murray JM, Beylergil SB, et al (2023) Objective assessment of eye alignment and disparity-driven vergence in Parkinson’s disease. Front Aging Neurosci 15:1217765. 10.3389/fnagi.2023.1217765

18. Nambiar P, Shaikh AG, Gupta P, Murray J, Ghasia FF (2025) Binocular dysfunction in Parkinson’s Disease: Decoding near triad dynamics and divergence deficits. Exp Eye Res 258:110458. 10.1016/j.exer.2025.110458

19. Gupta P, Beylergil S, Murray J, et al (2021) Effects of Parkinson Disease on Blur-Driven and Disparity-Driven Vergence Eye Movements. J Neuroophthalmol 41:442–451. 10.1097/wno.0000000000001422

20. Deuschl G, Schade-Brittinger C, Krack P, et al (2006) A Randomized Trial of Deep-Brain Stimulation for Parkinson’s Disease. N Engl J Med 355:896–908. 10.1056/nejmoa060281

21. Hikosaka O, Takikawa Y, Kawagoe R (2000) Role of the Basal Ganglia in the Control of Purposive Saccadic Eye Movements. Physiol Rev 80:953–978. 10.1152/physrev.2000.80.3.953

22. Bostan AC, Strick PL (2018) The basal ganglia and the cerebellum: nodes in an integrated network. Nat Rev Neurosci 19:338–350. 10.1038/s41583-018-0002-7

23. Wu T, Hallett M (2013) The cerebellum in Parkinson’s disease. Brain 136:696–709. 10.1093/brain/aws360

24. Rivaud-Pechoux S (2000) Improvement of memory guided saccades in parkinsonian patients by high frequency subthalamic nucleus stimulation. J Neurol Neurosurg Psychiatry 68:381–384. 10.1136/jnnp.68.3.381

25. Temel Y, Visser-Vandewalle V, Carpenter RHS (2008) Saccadic latency during electrical stimulation of the human subthalamic nucleus. Curr Biol 18:R412–R414. 10.1016/j.cub.2008.03.008

26. Yugeta A, Terao Y, Fukuda H, et al (2010) Effects of STN stimulation on the initiation and inhibition of saccade in Parkinson disease. Neurology 74:743–748. 10.1212/wnl.0b013e3181d31e0b

27. Shaikh AG, Antoniades C, Fitzgerald J, Ghasia FF (2018) Effects of Deep Brain Stimulation on Eye Movements and Vestibular Function. Front Neurol 9:444. 10.3389/fneur.2018.00444

28. Beylergil SB, Murray J, Noecker AM, et al (2021) Effects of subthalamic deep brain stimulation on fixational eye movements in Parkinson’s disease. J Comput Neurosci 49:345–356. 10.1007/s10827-020-00773-2

29. Beylergil SB, Murray J, Noecker AM, et al (2021) Temporal Patterns of Spontaneous Fixational Eye Movements: The Influence of Basal Ganglia. J Neuroophthalmol 42:45–55. 10.1097/wno.0000000000001452

30. Beylergil SB, Noecker AM, Petersen M, et al (2021) Subthalamic deep brain stimulation affects heading perception in Parkinson’s disease. J Neurol 269:253–268. 10.1007/s00415-021-10616-4

31. Rakshit A, Quagraine IM, Cakir GB, Shaikh AG, Ghasia FF (2026) Differential Fixation and Eye Alignment Patterns in Strabismus with and Without Amblyopia Across Viewing Conditions. J Eye Mov Res 19:47. 10.3390/jemr19030047

32. Quagraine IM, Murray J, Cakir GB, et al (2024) Evaluating Eye Tracking During Dichoptic Video Viewing with Varied Fellow Eye Contrasts in Amblyopia. Invest Ophthalmol Vis Sci 65:11. 10.1167/iovs.65.14.11

33. Engbert R, Kliegl R (2003) Microsaccades uncover the orientation of covert attention. Vision Res 43:1035–1045. 10.1016/s0042-6989(03)00084-1

34. Quagraine I, Cakir B, Mandava A, et al (2026) Visually Guided Saccades in Amblyopia and Strabismus: The Roles of Sensory Deficits and Nystagmus. Invest Ophthalmol Vis Sci 67:2. 10.1167/iovs.67.6.2

35. Yang Q, Kapoula Z (2004) Saccade–vergence dynamics and interaction in children and in adults. Exp Brain Res 156:212–223. 10.1007/s00221-003-1773-1

36. Yang Q, Bucci MP, Kapoula Z (2002) The latency of saccades, vergence, and combined eye movements in children and in adults. Invest Ophthalmol Vis Sci 43:2939–2949

37. Hanuška J, Bonnet C, Rusz J, et al (2015) Fast vergence eye movements are disrupted in Parkinson’s disease: A video-oculography study. Parkinsonism Relat Disord 21:797–799. 10.1016/j.parkreldis.2015.04.014

38. Joshi AC, Das VE (2013) Muscimol inactivation of caudal fastigial nucleus and posterior interposed nucleus in monkeys with strabismus. J Neurophysiol 110:1882–1891. 10.1152/jn.00233.2013

39. Middleton FA, Strick PL (2000) Basal ganglia and cerebellar loops: motor and cognitive circuits. Brain Res Rev 31:236–250. 10.1016/S0165-0173(99)00040-5

40. Scheiman M, Gallaway M, Frantz KA, et al (2003) Nearpoint of convergence: test procedure, target selection, and normative data. Optom Vis Sci 80:214–225. 10.1097/00006324-200303000-00011

41. Hung GK, Ciuffreda KJ, Rosenfield M (1996) Proximal contribution to a linear static model of accommodation and vergence. Ophthalmic Physiol Opt 16:31–41. 10.1046/j.1475-1313.1996.95001107.x

42. Horwood AM, Riddell PM (2008) The use of cues to convergence and accommodation in naïve, uninstructed participants. Vision Res 48:1613–1624. 10.1016/j.visres.2008.04.023

43. Leigh RJ, Zee DS (2015) The Neurology of Eye Movements, 5th edn. Oxford University Press, New York. 10.1093/med/9780199969289.001.0001

44. Mehta RH, Nambiar P, Kilbane C, Ghasia FF, Shaikh AG (2026) Objective predictors of visual quality of life in Parkinson’s disease. Mov Disord. 10.1002/mds.70605

